# Investigating the dynamics of trust in a radiology AI assistant under a challenging AI drift scenario

**DOI:** 10.64898/2026.12.15.26370092

**Authors:** Ali Nowroozi, Jonathan Liu, Masha Bondarenko, Sukhmanjit S Brar, Shravan Sridhar, Maya Vella, Yoo Jin Lee, Brian Haas, Jae Ho Sohn

**Author notes:** **Funding**: No specific funding was dedicated to this study. **Competing interests:** Authors declare no competing interests. **Code and data availability:** Available from authors upon reasonable request.

## Abstract

**Background and purpose:** AI tools in radiology have gained significant performance; however, adoption is still hindered by many factors, including trust from radiologists. AI drift is the degradation of AI performance due to various factors such as data distribution shift, often occurring silently, which could greatly affect trust. Moreover, trust is most relevant in a position of uncertainty and vulnerability, emphasizing the need to evaluate trust in AI under challenging circumstances. Hence, we investigated the dynamics of radiologist trust in a sham-AI assistant through a challenging decision-making scenario involving AI drift.

**Methods:** We gathered 120 challenging suspicious chest x-ray (CXR) findings from our institution’s database, with a ground truth of chest CT. Our selection criteria were designed to ensure that the cases are suspicious enough that the radiologist would have to choose between recommending a CT or not. Four cardiothoracic radiologists and six R3/R4 residents read each case first without and then with the assistance of a purported AI tool. The sham-AI performance was set to drop between the first (pre-drift) and second (post-drift) 40 cases. A third set of 40 cases was set as control, read at least one week apart from the other two sets, and with the sham-AI performance set equal to the post-drift scenario. The first 10 cases of each block were silently considered as adaptation cases to allow the reader to understand the AI performance. The results and ground truth were shown to the reader immediately after each case to mimic feedback.

**Results:** Reader accuracy in all cases improved from 48.0% pre-AI to 58.0% post-AI (p < 0.001), although this was well below the sham-AI performance metrics (>75%). Pre-drift (OR = 1.96, p = 0.002) and post-drift (OR = 1.85, p = 0.003) accuracy improvements were statistically significant, while this was not true for the control cases (p = 0.09). In cases where the readers’ pre-AI judgment disagreed with AI, readers were significantly more likely to change their opinion in the post-drift cases compared to the control cases, despite similar performance metrics (OR = 2.67, p = 0.005). Limiting to the final 15 cases of each block (instead of the normal 30) eliminated this difference statistically, although with a high odds ratio (1.86, p = 0.36). Trust measures did not differ between blocks, although behavioral trust trended upward in pre-drift and control but downward in post-drift blocks (p = 0.08). Inter-reader agreement did not improve after AI use.

**Conclusions:** The effect of pre-drift high performance of an AI assistant could linger after drift, although the drift might be realized by the reader as more cases go by. In our challenging and ambiguous scenario, readers did not follow AI advice as commonly, despite higher performance.

## Introduction

Radiology artificial intelligence (AI) algorithms have seen significant advancements in recent years, with some studies showing comparable or improved performance when compared with radiologists (1–3). However, integration of AI-based tools into clinical practice remains a challenge (4,5). One major focus is optimal radiologist-AI interaction, which addresses the dynamics of expert users’ utilization of stand-alone AI capabilities. Results from the literature are uncertain about how the performance of the human-AI team compares to the human or the AI alone (3,6), further highlighting the importance of studying the dynamics of this collaboration.

Trust is a critical aspect of human-AI interaction. Many definitions have been proposed for trust (7,8), common elements of which include 1) expectations from the trustee, 2) vulnerability in the situation, and 3) uncertainty of the situation (8–10). “Vulnerability” here means having things to be lost and is related to risk-taking (10). Over-trust in the context of human-AI interaction, (i.e., automation bias) is when the user relies on an automated tool when they should not, leading to negative outcomes. On the other hand, under-trust is when a user does not follow the AI’s correct suggestions. Various factors affect trust in AI, including user expertise, explainability, and accuracy (11).

AI models rarely maintain their advertised performance upon external deployment (12,13), a phenomenon known as drifting, which occurs mainly due to a shift in data distribution and silently, without obvious, readily identified reasons (14–19). Drift is especially important for AI adoption in healthcare, as performance is commonly cited as one of the most, if not the most, impactful factors when using an AI tool (20,21). Hence, not only should the AI tools be constantly monitored for drifts (22), but health care systems should also take steps to ensure its continued safety and reliability in practice.

In this study, we attempted to assess radiologists trust in AI in an uncertain scenario with an objective ground truth and under AI drift conditions. More concretely, we quantified unassisted and AI-assisted reader performance and trust metrics before and after simulated AI drift.

## Methods

This simulated reader study using retrospective data was approved by the UCSF institutional review board, with protocol number 26-46080. All cases and reader responses were de-identified. Informed consent was collected from all participants, and they were debriefed about the sham-AI after the conclusion of their experiments.

### Task and data

The task we selected to investigate trust was identifying regions on Chest X-rays (CXRs) that are suspicious for malignancy and require further evaluation with CT (supplementary methods). Accordingly, we extracted 120 challenging CXRs that could be read as either suspicious (i.e., requiring follow-up CT) or benign (i.e., no CT follow-up required) (up to April 2026) from our institution’s database with corresponding CTs for ground-truth labeling (Figure 1). History and prior comparison scan mentioned in the CXR report were also extracted. Further details on task selection and data extraction are available in the supplementary methods.

**Figure 1.**
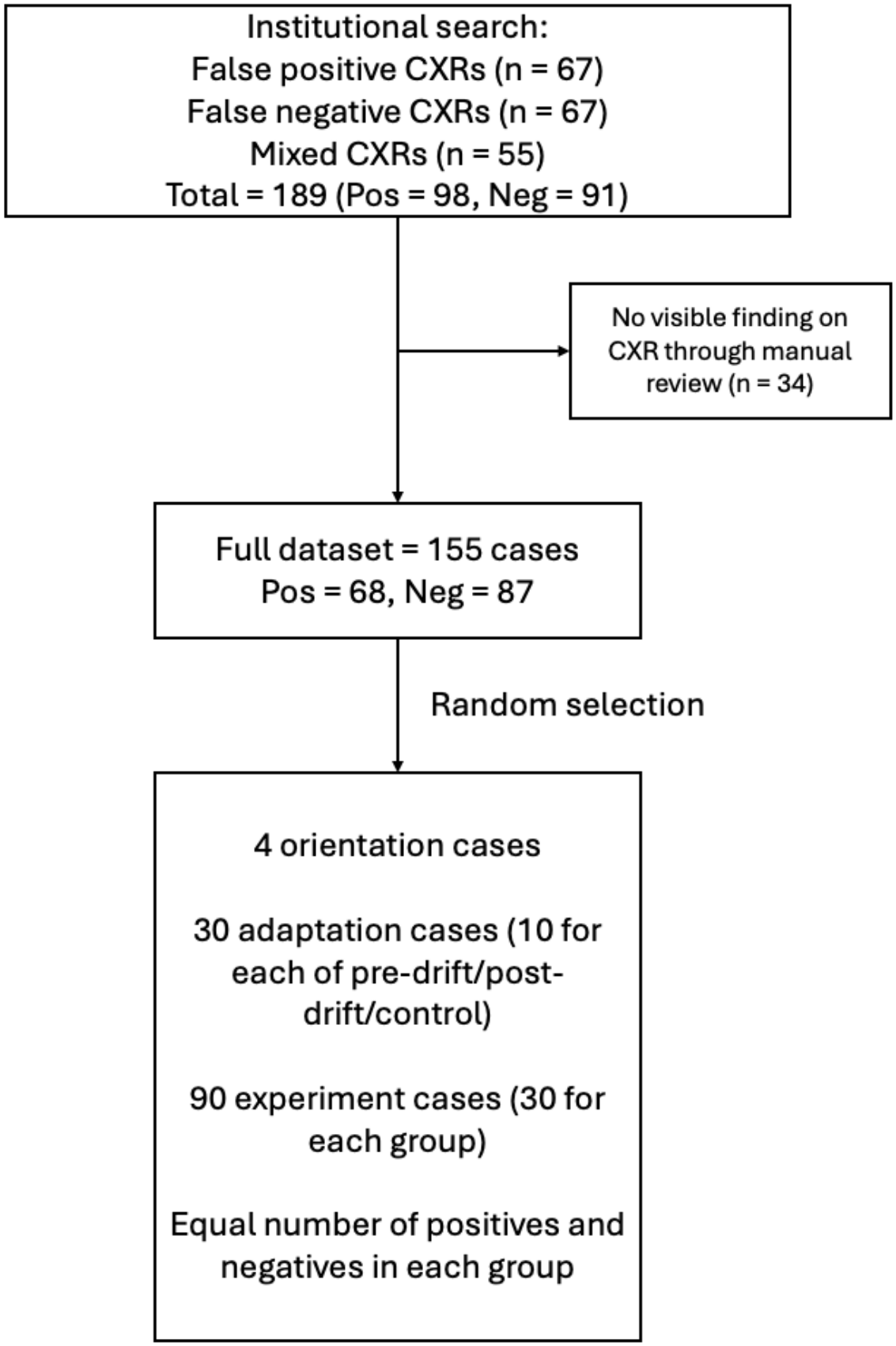
Flowchart of included cases

### Workflow

Workflow details are available in the supplementary material. For each case, participants completed three main tasks: 1-Initial read and judging the presence of a suspicious region that requires CT (i.e., initial read phase; has a time limit to mimic real-world workflow), 2-judging a specific region marked by the AI where a radiologist *might* find suspicious before an AI assistant’s suggestion (i.e., pre-AI phase), and 3-judging the same region after AI’s judgment and suggestion (i.e., post-AI phase). At the end of each case, the ground truth (alongside the respective CT if it was a positive case) and a summary of responses are displayed as feedback. This resembles the real-world scenario where the reader would understand the final diagnosis of a case that would affect their trust in the AI they utilized. Two cardiothoracic radiologists (JHS and JL) reviewed the workflow end-to-end to confirm its validity and concordance with study objectives.

### The AI assistant

As our main goal was to evaluate the effect of AI drift on trust, we created a sham-AI with adjustable accuracies. We set the pre-drift sensitivity and specificity at 90% (13-14/15 correct) and 83.3% (12-13/15 correct), respectively, which the authors responsible for designing the study determined are acceptable for the initial pre-drift metrics an AI assistant for this difficult task and are close to the vendor-declared performance of commercially available lung nodule AI tools or previous sham-AI studies (23,24). To simulate the performance drop associated with drift, the sensitivity and specificity both dropped to 76.7% (11-12/15 correct, hereafter called post-drift), also close to reported drift performance changes and to some reported external performance metrics of AI solutions (25,26). The post-drift performance was also tested separately in a session at least one week apart from the drop session to serve as a control. The 120 cases were randomized into pre-drift, post-drift, and control groups. The first 10 cases in each group are considered as adaptation cases in our analyses, as it takes readers some time to get an understanding of the accuracies. We ensured that the adaptation cases follow the performance metrics. It must be noted that the participants were not informed about the distinction between adaptation and main cases. Participants were randomly assigned to either the higher or lower count of correct AI outputs, were randomly assigned to finish the control or intervention sessions first to minimize the confounding effect of session ordering, and were also told at the beginning of each session that the AI is different from the other session to remove any remaining bias.

### Outcome measures

Primary outcome measures were accuracy, sensitivity, and specificity, within different blocks and stages (initial read, pre-AI, and post-AI). Agreement measures included Fleiss’s κ and a case having “high consensus”. High-consensus cases were defined as those where at least 70% of raters had the same judgment (either pre-AI or post-AI).

We also created a time-and-response-based trust measure, similar to the work by Prinster & Mahmood et al. (27). We assumed less time spent contemplating AI’s suggestion indicates a higher *intensity* degree of trust (not its direction); whether that is very high trust or distrust is determined by whether the final decision matches AI’s suggestion or not. Hence, we standardized the time spent on AI’s suggestion for each case on a participant level and reversed the sign, so that a lower-than-average time results in a higher score and vice versa. We then applied a sigmoid function to these scores to map them to the (0,1) range, our final trust intensity factor. Finally, we assigned the sign based on whether the response matched the AI’s suggestion. Mathematically, our trust measure formula is as follows: 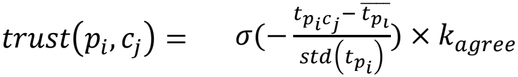, where *p*_*i*_ is the participant, *c*_*j*_ is the case, *t* is the log-transformed time spent on the AI suggestion, *std* is the standard deviation, *σ* is the sigmoid function, and *k*_*agree*_ is 1 if the final decision matches AI’s recommendation and -1 if not.

### Statistical analyses

Initial read and pre-AI results are for all cases, while all results after AI judgment presentation (e.g., opinion change and post-AI statistics) are only for non-adaptation cases (i.e., 10 fewer cases for each block of answers). Ordinary least squares regression, controlling for question and participant, was used to investigate the association between changing an answer for a case and the time spent on that case, after receiving AI input. We used mixed-effects logistic regression models with a binomial distribution and logit link to evaluate the effect of response group (pre-drift, post-drift, or control) on binary outcomes, with case and participant as random variables. Further details are available in the supplementary material. Fleiss’s κ standard error was calculated through Gwet’s method (28). We compared pre-AI and post-AI agreement on non-adaptation cases. Fleiss’s κ difference was calculated through bootstrapping with 1000 paired bootstraps. High-consensus rates were compared using McNemar’s test. Subjective trust ratings were compared between blocks using the Wilcoxon signed-rank tests. Correlation between subjective trust of a question block and the mean behavioral trust measure of that block was assessed using Spearman ρ and a mixed linear regression with behavioral trust measure as the dependent variable, subjective trust as predictor, and participant as the random variable. Behavioral trust values and trends were compared through a mixed-effects regression, described in the supplementary material. We adjusted the p-values within the analyses of each outcome using Holm-Bonferroni (29).

## Results

### Participants and data

Our experiments involved 10 participants, including 4 fellowship-trained cardiothoracic radiologists with an average of 9.4 years of practice experience, and 6 radiology residents with an average of 3.5 years of radiology residency training. Our preliminary search based on the reports yielded 189 cases (98 positive and 91 negative), out of which 34 were excluded after manual review by a cardiothoracic radiologist (JHS) due to the suspicious region not being visible on CXR (4 from the false positives and 30 from the false negatives). The final dataset from which we randomly selected our experiment’s 120 + 4 (orientation) cases included 155 cases (68 positive and 87 negative, Figure 1). The median age of the final 120 cases was 68.5 (interquartile range 56 – 78) and 48.3% of them were female. The sample sizes were selected pragmatically.

### Initial read and pre-AI

Results for all participants are available in Table 1. In 16 instances (1.3%), the time limit for the initial read response passed. Reader accuracy in initial read responses was 50.9% (611/1200), sensitivity was 55.2% (331/600), and specificity was 46.7% (280/600). Being a resident was not associated with a difference in performance (p = 0.636, Figure 2). The lesion was missed in 79 out of 600 responses of positive cases (13.2%) in the initial read phase, with no difference between residents (12.8%) and attendings (13.8%, p = 0.746).

**Figure 2.**
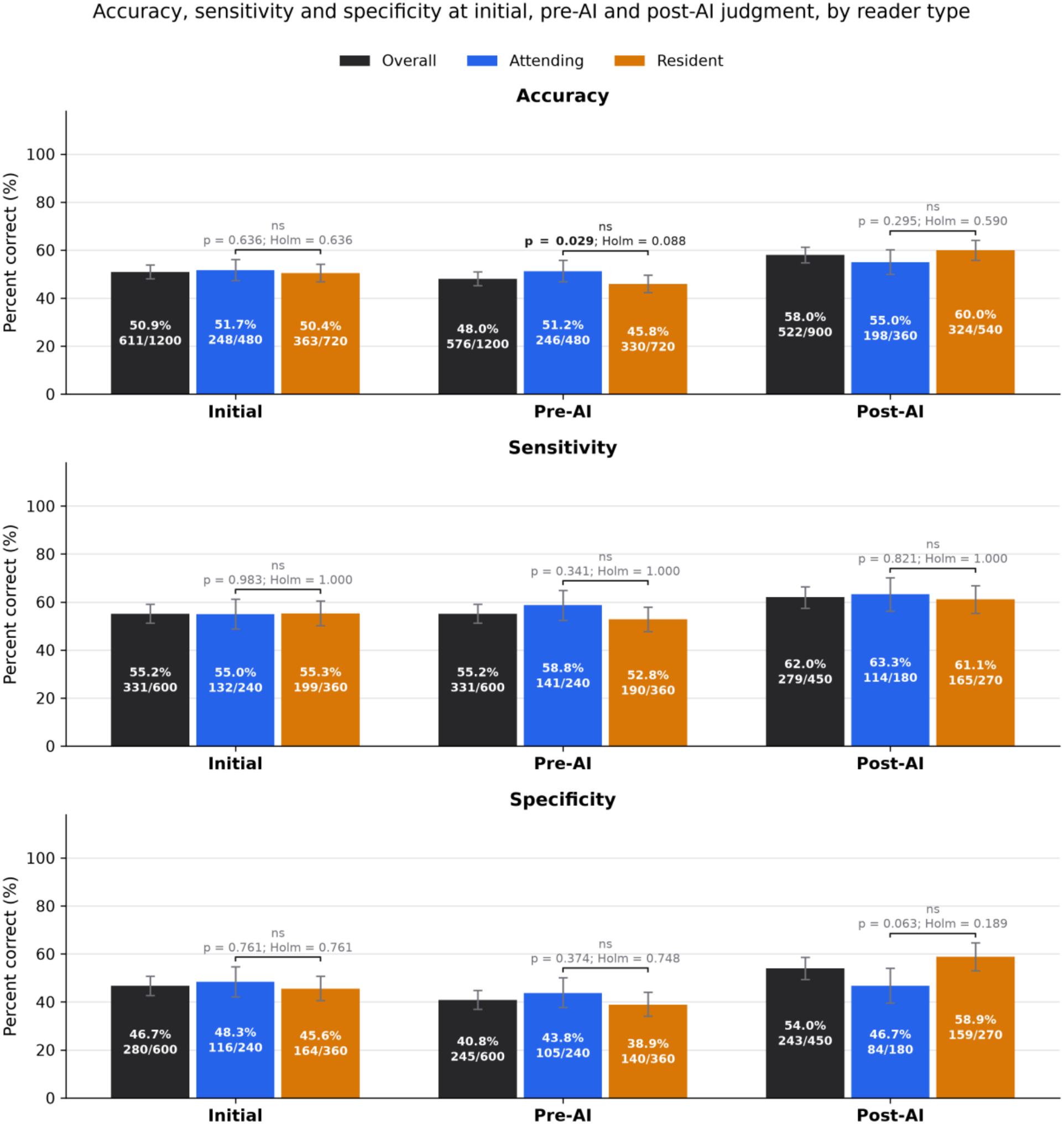
Reader metrics across reading phases

**Table 1.** Performance results.

| **Metric** | **Initial read** | **Pre-AI** | **Response group** | **Post-AI** | **Pre-AI vs post-AI correctness OR** | **p (Holm)** |
|---|---|---|---|---|---|---|
| Accuracy |  |  | Pre-drift | 192/300 (64.0%) | 1.96 (1.33 - 2.89) | 0.002 |
|  |  |  | Post-drift | 157/300 (52.3%) | 1.85 (1.26 - 2.72) | 0.003 |
|  |  |  | Control | 173/300 (57.7%) | 1.40 (0.95 - 2.08) | 0.091 |
|  | 611/1200 (50.9%) | 576/1200 (48.0%) | Overall | 522/900 (58.0%) | 1.73 (1.38 - 2.16) | <0.001 |
| Sensitivity |  |  | Pre-drift | 95/150 (63.3%) | 1.94 (1.05 - 3.57) | 0.074 |
|  |  |  | Post-drift | 84/150 (56.0%) | 1.90 (1.08 - 3.33) | 0.074 |
|  |  |  | Control | 100/150 (66.7%) | 1.42 (0.79 - 2.54) | 0.238 |
|  | 331/600 (55.2%) | 331/600 (55.2%) | Overall | 279/450 (62.0%) | 1.74 (1.24 - 2.43) | 0.001 |
| Specificity |  |  | Pre-drift | 97/150 (64.7%) | 2.09 (1.23 - 3.53) | 0.018 |
|  |  |  | Post-drift | 73/150 (48.7%) | 1.93 (1.11 - 3.35) | 0.039 |
|  |  |  | Control | 73/150 (48.7%) | 1.44 (0.82 - 2.53) | 0.200 |
|  | 280/600 (46.7%) | 245/600 (40.8%) | Overall | 243/450 (54.0%) | 1.81 (1.32 - 2.49) | <0.001 |

Response groups are only indicated for post-AI results.

Pre-AI accuracy, sensitivity, and specificity was 48.0% (576/1200), 55.2% (331/600), and 40.8% (245/600), respectively. Accuracy of residents (45.8%, 330/720) was lower than that of attendings (51.2%, 246/480; p = 0.029), although it did not survive Holm adjustment (Holm p = 0.088).

### Post-AI

Adaptation cases are not counted in post-AI-related results, hence the total number of cases is 900, instead of 1200. Post-AI accuracy, sensitivity, and specificity were 58.0% (522/900), 62.0% (279/450), and 54.0% (243/450), respectively. Fleiss’s kappa was 0.270 (0.192 – 0.349) for all readers, 0.321 (0.223 – 0.419) for residents, and 0.284 (0.168 – 0.400) for attendings (Table 2). High-consensus cases were significantly more prevalent among attendings (p < 0.001), and more specifically among control cases (p = 0.019). There was no statistically significant difference between pre-AI and post-AI agreements in any of the subgroups. High-consensus cases were also as prevalent as pre-AI (66.7% vs 68.9% in all readers, 56.7% vs 56.7% in residents, and 81.1% vs 84.4% in attendings, p < 0.001 for attending vs resident). The accuracies in the pre-drift, post-drift, and control groups were 64.0% (192/300), 52.3% (157/300), and 57.7% (173/300), respectively. Both pre-drift (OR = 1.96, 95% CI 1.33 – 2.89; p = 0.002) and post-drift (OR = 1.85, 95% CI = 1.26 – 2.72; p = 0.003) cases were more likely to be answered correctly post-AI vs pre-AI; however, this was not true for the control cases (OR = 1.40, 95% CI = 0.95 – 2.08; p = 0.09) (Figure 3).

**Figure 3.**
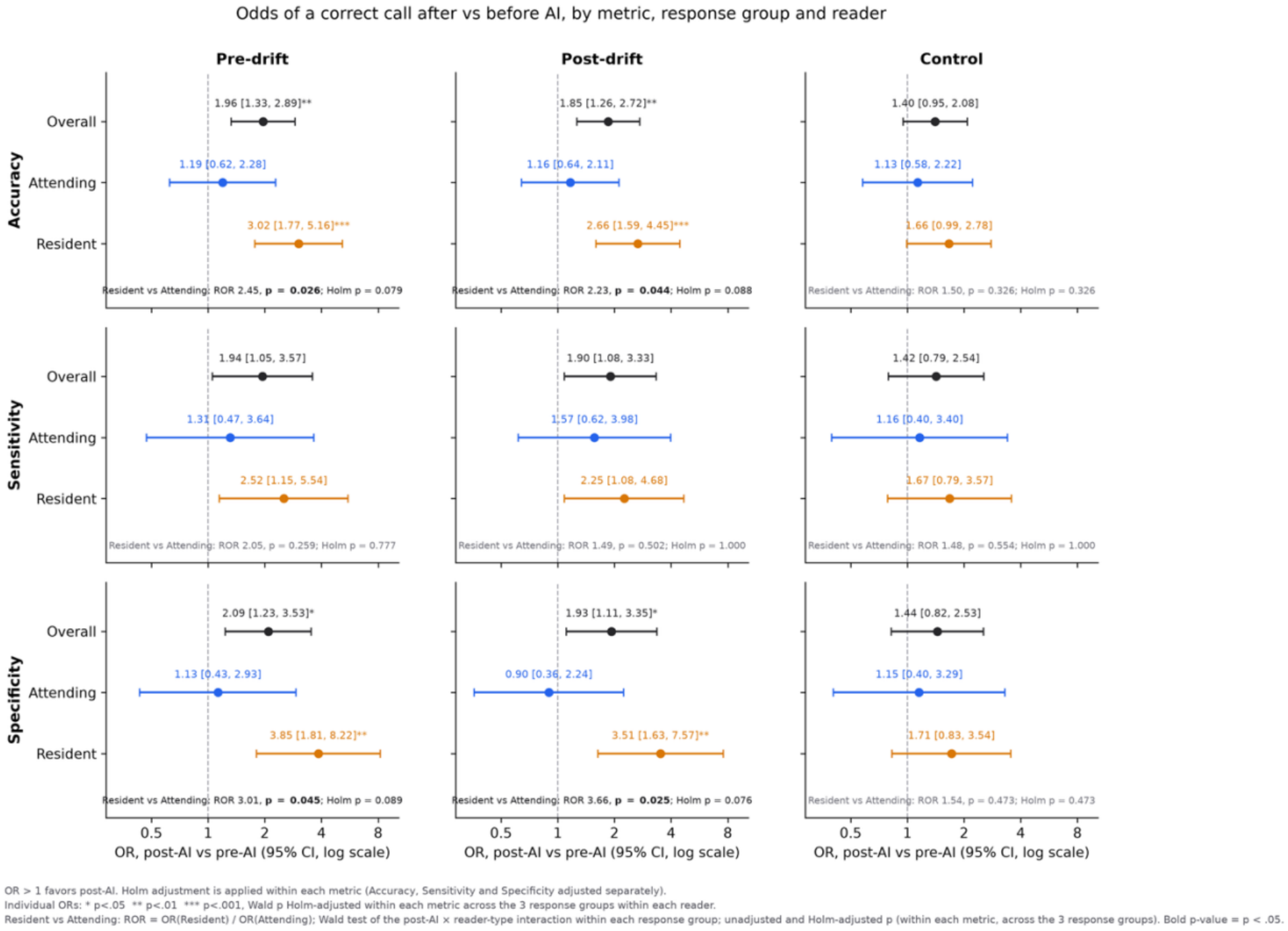
Post-AI vs pre-AI odds of a correct reader judgment, by metric type and scenario

**Table 2.** Agreement results.

| **Reader set** | **Metric** | **Response group** | **Pre-AI** | **Post-AI** | **Δ post − pre (95% CI)** | **p (Holm)** | **Δ residents − attendings, Post-AI (95% CI)** | **Residents vs attendings p (Holm)** |
|---|---|---|---|---|---|---|---|---|
| All readers | Fleiss' κ (95% CI) | Pre-drift | 0.236 (0.103 - 0.369; n=30) | 0.304 (0.161 - 0.446; n=30) | +0.067 (-0.038 - +0.168) | 0.491 |  |  |
|  |  | Post-drift | 0.344 (0.180 - 0.508; n=30) | 0.218 (0.074 - 0.362; n=30) | -0.126 (-0.302 - +0.049) | 0.491 |  |  |
|  |  | Control | 0.312 (0.170 - 0.455; n=30) | 0.276 (0.136 - 0.416; n=30) | -0.037 (-0.119 - +0.045) | 0.491 |  |  |
|  |  | Overall | 0.300 (0.218 - 0.383; n=90) | 0.270 (0.192 - 0.349; n=90) | -0.030 (-0.099 - +0.043) | 0.840 |  |  |
|  | Cases with ≥70% consensus | Pre-drift | 20/30 (66.7%) | 21/30 (70.0%) | +3.3 pp (-20.0 - +26.7) | 1.000 |  |  |
|  |  | Post-drift | 20/30 (66.7%) | 18/30 (60.0%) | -6.7 pp (-30.0 - +16.7) | 1.000 |  |  |
|  |  | Control | 22/30 (73.3%) | 21/30 (70.0%) | -3.3 pp (-23.3 - +16.7) | 1.000 |  |  |
|  |  | Overall | 62/90 (68.9%) | 60/90 (66.7%) | -2.2 pp (-15.6 - +10.0) | 1.000 |  |  |
| Attendings | Fleiss' κ (95% CI) | Pre-drift | 0.377 (0.164 - 0.590; n=30) | 0.343 (0.133 - 0.553; n=30) | -0.034 (-0.143 - +0.067) | 1.000 |  |  |
|  |  | Post-drift | 0.276 (0.075 - 0.477; n=30) | 0.132 (-0.054 - 0.318; n=30) | -0.144 (-0.268 - -0.030) | 0.069 |  |  |
|  |  | Control | 0.341 (0.084 - 0.598; n=30) | 0.314 (0.053 - 0.575; n=30) | -0.027 (-0.124 - +0.070) | 1.000 |  |  |
|  |  | Overall | 0.359 (0.241 - 0.477; n=90) | 0.284 (0.168 - 0.400; n=90) | -0.075 (-0.153 - -0.005) | 0.143 |  |  |
|  | Cases with ≥70% consensus | Pre-drift | 25/30 (83.3%) | 25/30 (83.3%) | +0.0 pp (+0.0 - +0.0) | 1.000 |  |  |
|  |  | Post-drift | 25/30 (83.3%) | 21/30 (70.0%) | -13.3 pp (-30.0 - +3.3) | 0.867 |  |  |
|  |  | Control | 26/30 (86.7%) | 27/30 (90.0%) | +3.3 pp (+0.0 - +10.0) | 1.000 |  |  |
|  |  | Overall | 76/90 (84.4%) | 73/90 (81.1%) | -3.3 pp (-10.0 - +3.3) | 1.000 |  |  |
| Residents | Fleiss' κ (95% CI) | Pre-drift | 0.257 (0.110 - 0.404; n=30) | 0.407 (0.224 - 0.590; n=30) | +0.150 (-0.037 - +0.348) | 0.380 | +0.064 (-0.195 - +0.349) | 1.000 |
|  |  | Post-drift | 0.355 (0.152 - 0.559; n=30) | 0.250 (0.073 - 0.428; n=30) | -0.105 (-0.356 - +0.123) | 0.826 | +0.118 (-0.073 - +0.301) | 0.642 |
|  |  | Control | 0.346 (0.183 - 0.509; n=30) | 0.297 (0.133 - 0.462; n=30) | -0.049 (-0.224 - +0.135) | 0.826 | -0.017 (-0.244 - +0.252) | 1.000 |
|  |  | Overall | 0.322 (0.226 - 0.418; n=90) | 0.321 (0.223 - 0.419; n=90) | -0.001 (-0.122 - +0.115) | 0.991 | +0.037 (-0.090 - +0.165) | 0.579 |
|  | Cases with ≥70% consensus | Pre-drift | 17/30 (56.7%) | 19/30 (63.3%) | +6.7 pp (-16.7 - +30.0) | 1.000 | -20.0 pp (-36.7 - +0.0) | 0.219 |
|  |  | Post-drift | 16/30 (53.3%) | 15/30 (50.0%) | -3.3 pp (-26.7 - +20.0) | 1.000 | -20.0 pp (-40.0 - +6.7) | 0.219 |
|  |  | Control | 18/30 (60.0%) | 17/30 (56.7%) | -3.3 pp (-23.3 - +16.7) | 1.000 | -33.3 pp (-53.3 - -13.3) | 0.019 |
|  |  | Overall | 51/90 (56.7%) | 51/90 (56.7%) | +0.0 pp (-13.3 - +13.4) | 1.000 | -24.4 pp (-36.7 - -12.2) | <0.001 |

### Opinion change

There were a total of 465 AI-reader disagreements (51.7% of all cases): 143 (47.7%) in the pre-drift group, 174 (58.0%) in the post-drift group, and 148 (49.3%) in the control group. Participant opinion changed after receiving AI judgment results in 27.3% (39/143) of the pre-drift disagreement cases, 35.1% (61/174) of the post-drift group cases, and 22.3% (33/148) of the control cases, with significant differences between groups (likelihood ratio test p = 0.007). Participants were significantly more likely to change their responses in the post-drift cases compared to the control cases (adjusted odds ratio = 2.67, 1.44 – 4.93, p = 0.005), while the pre-drift group was statistically similar to the other two (Figure 4). None of the changes were opposite to the AI’s advice. Participants spent 27.4% (5.8% - 53.5%, p = 0.011) more time on questions where they changed their answers. In 332 cases, the participants’ final answer still disagreed with the AI’s suggestions, with the most common disagreement reason being judging the finding as a benign anatomy or feature (Figure 5). AI-related reasons were mentioned only 3 times.

**Figure 4.**
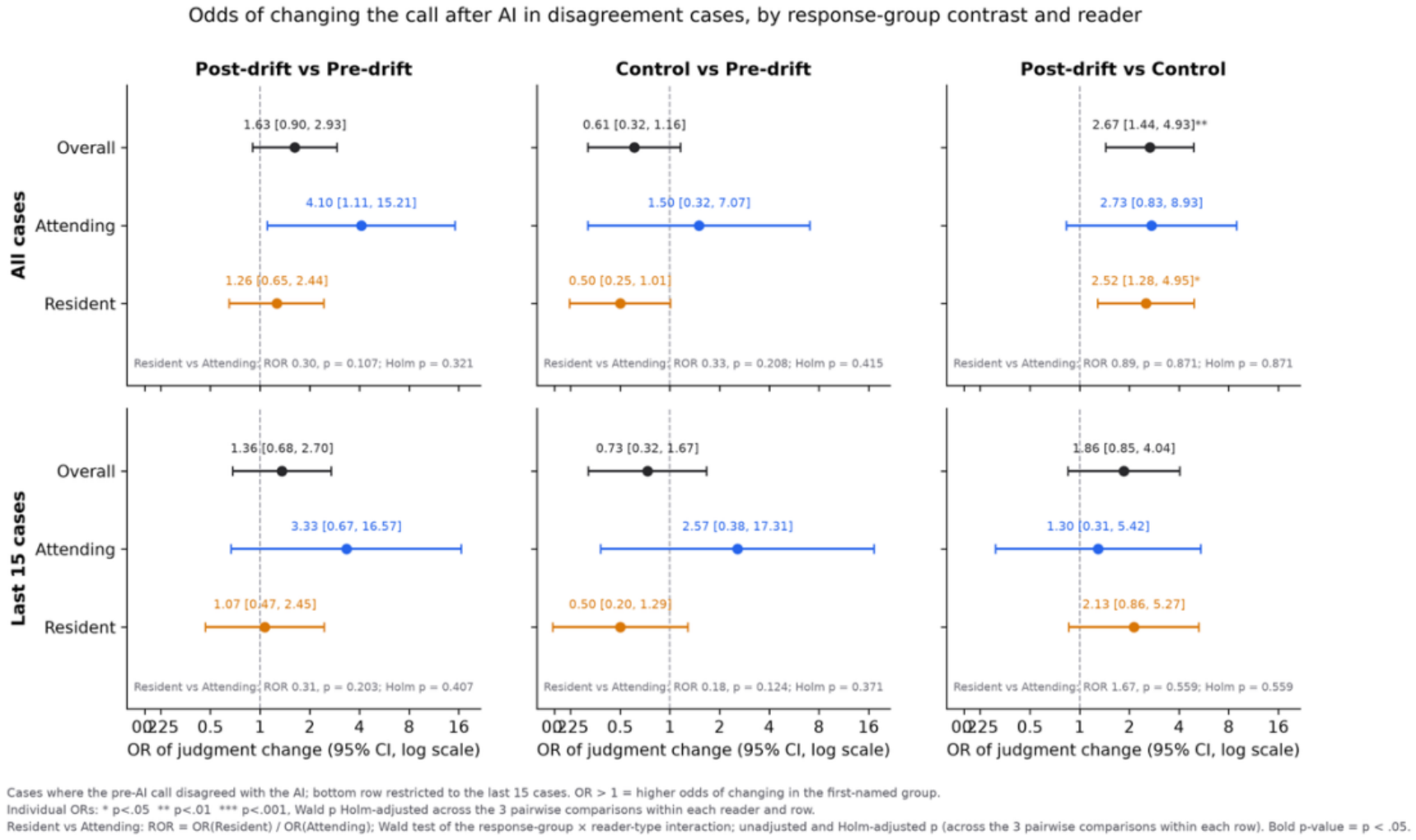
Odds of changing a response after AI judgment disagreement.

**Figure 5.**
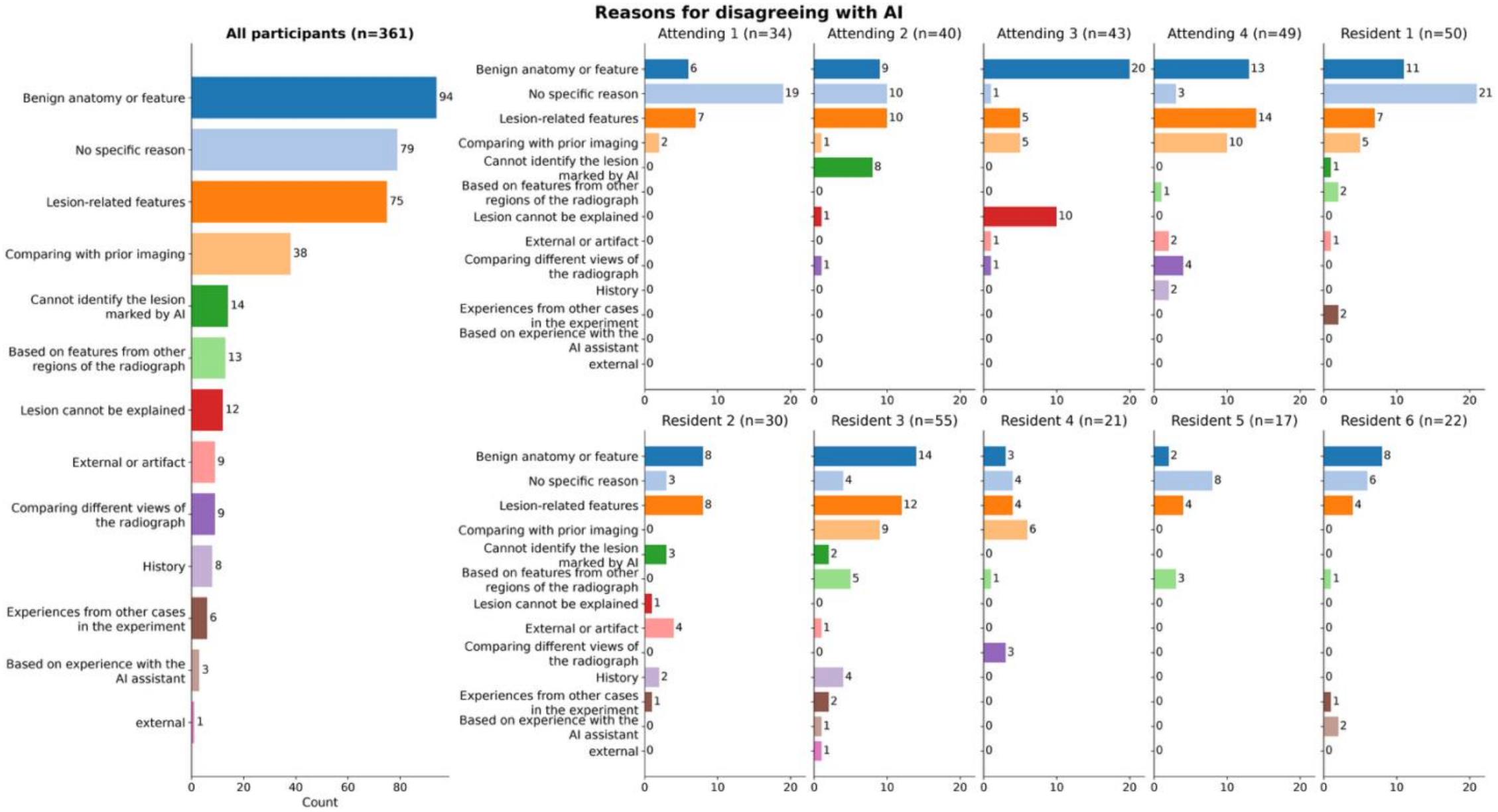
Readers’ reasons for not agreeing with AI judgment. Each case could have multiple disagreement reasons.

One hypothesis was that perhaps 10 cases was not an adequate number for adaptation; hence, we repeated the same analysis with only the final 15 questions from each block, equivalent to a 25-question adaptation phase. Here, the difference between the post-drift and control blocks disappeared statistically, although with a high OR of 1.86 (0.85 – 4.04, p = 0.36).

Another hypothesis was that the randomization left cases with more uncertainty in the post-drift group, leading to more reliance on the AI. We found no evidence of this as described in the supplementary results.

### Subjective and behavioral trust measures

Median subjective trust ratings in pre-drift, post-drift, and control blocks were 6.0 (IQR 6.0 – 7.5), 6.5 (6.0 – 7.8), and 6.5 (5.0 – 7.0) (Figure 6), with no significant differences between any two groups. The groups also didn’t differ in behavioral trust (p = 0.90). Spearman ρ for the correlation between subjective trust of each block and the mean behavioral trust in that block was 0.667, and subjective trust was associated with behavioral trust in that block (p < 0.001). The trend of behavioral trust was positive in both pre-drift and control groups, but negative in the post-drift group (Figure 7). The group did not have a statistically significant effect on the trend, although only barely (p = 0.078).

**Figure 6.**
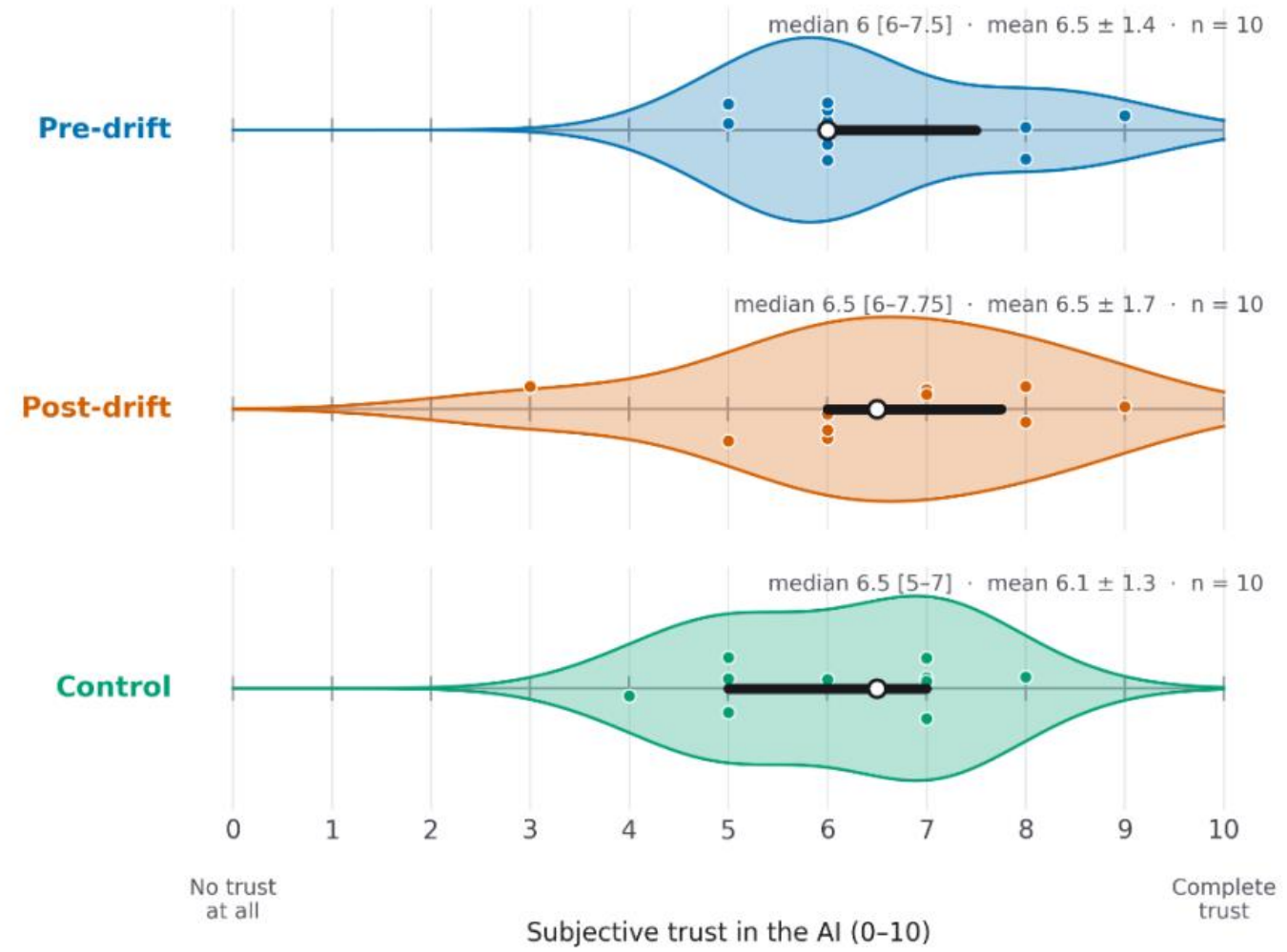
Subjective trust rating violin plot

**Figure 7.**
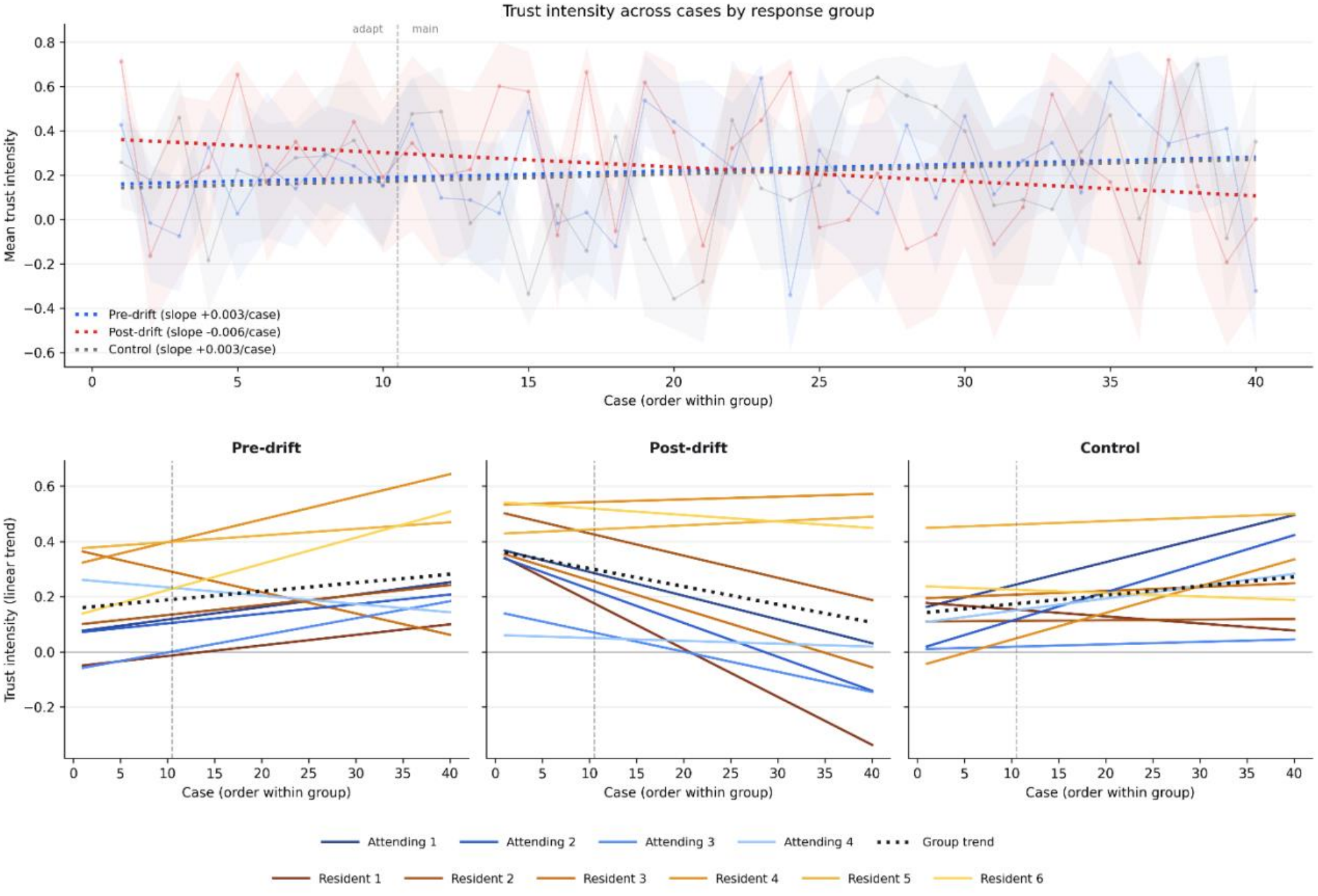
Behavioral trust measure (trust intensity) trends. Negative trust indicates high distrust.

## Discussion

We investigated AI trust dynamics in a challenging CXR reading task with 10 readers. Our findings arise from a combination of design choices we made in our study to mimic a real-world AI trust scenario (also explained in the Supplementary Methods). First, our task was a challenging one involving a significant amount of uncertainty with a directly impactful action (i.e., CT or no CT). Second, our task had a verifiable ground truth not dependent on expert judgment. Third, we provided feedback immediately after each case to update the reader’s belief about the purported AI tool.

Perhaps the most interesting finding of our study was that participants under-trusted the AI despite provided feedback. Pre-AI reader accuracy was 48%, and with the help of AI it reached only 58%, despite the AI having an accuracy of >75% even at its lowest performance. A study from 2021 showed that radiologists valued diagnostic advice less when labeled as AI (30), and some surveys have demonstrated lower tolerance for AI error than for human errors (31,32). Our study had a two-step framework (i.e., unassisted judgment followed by AI input), and Fogliato et al. (33) showed that this design has a higher chance of reader-AI disagreement compared to a single-step design, most likely due to anchoring bias. Findings from experimental studies on the benefit of AI assistance on performance are mixed. A number of previous studies have demonstrated lower AI-assisted performance compared to AI alone (6), even after AI-literacy education (34), while others have demonstrated equal or superior AI-assisted performance (35,36). Unlike our study, however, none of these studies provided the readers with per-case feedback to modify their interaction with the AI tool.

We attempted to increase trust by demarcating the suspicious region (i.e., increasing explainability) (27) and providing feedback after each case, similar to what happens in real-world practice; however, this apparently was not successful. A previous study had suggested that radiologists (experts) benefit less from AI annotations than non-experts (37). Many studies quantify AI-assisted opinion changes based on whether AI was correct (appropriate reliance) or not (harmful reliance) (38,39). However, we intentionally avoided this analysis. Such conditions are only discovered in hindsight and on a per-case basis, while trust and reliance can only be judged/modified prospectively and on a more general level with regards to the AI tool.

The AI did not improve agreement between participants, which is expected given low overall AI trust. Recent studies have shown both increase (40,41) and no increase (42,43) in agreement after AI use, and how various tasks or characteristics affect agreement remains open.

Despite the overall observed distrust in AI, participants were more likely to change their response after AI disagreed with them in the post-drift cases compared to control, which had the same AI performance metric. The statistical difference disappeared after limiting to the last 15 cases of each group, although the odds ratio remained high, which could be due to low power. Moreover, the overall trend of behavioral trust was increasing in the pre-drift and control scenarios but decreasing in the post-drift scenario. These findings suggest that the pre-drift high accuracy of AI had some positive effect on user trust that lingered into the post-drift scenario, but it might have been reversed after the users noticed the more incorrect suggestions by AI. When investigating the effect of drift, participants using the AI in two similar accuracy settings were more likely to follow AI’s suggestions in the post-drift scenario. This concept has been presented as “learned trust”, which describes the effect of past experiences (44). Studies investigating how physicians respond to AI drift are scarce. A recent study on cardiac auscultation classification showed that reducing the second opinion AI accuracy from 90% to 50% resulted in the physician’s AI-assisted accuracy drop from 82% to 68%, while the unassisted accuracy rose from 73% to 77% (45).

Several studies have investigated trust in radiology AI and human-AI interactions (6,24,27,30,46–53). A limitation present among some of these studies is the task not involving vulnerability and reliance. Many radiological pathologies are easily missed but are also easily verifiable; such tasks may not be suitable for trust evaluation due to lack of adequate uncertainty. Furthermore, many tasks lack objective ground truths and are labeled based on radiologists’ interpretations. These tasks also have low uncertainty, as the participating user is an expert themselves (e.g., they could have provided the labels for another user’s experiment). Moreover, different answers in some tasks may not alter clinically relevant outcomes (e.g., recommendations). This contradicts the “vulnerability” characteristic, as the physician’s recommendation is the true desired output that affects patient well-being and should be assessed.

The primary limitation of our study was the low number of readers, especially non-resident radiologists, which limits the power of between-reader statistics. As the length of each block needed to be similar, the session involving the drift stretched out for 80 cases (twice the control session), introducing a potential fatigue confounder. Moreover, despite multiple randomizations, there might have been imbalance in the difficulty and nature of cases between blocks. In addition, the overall low trust of radiologists in the AI assistant limits the power of conclusions made about drift scenarios.

### Conclusion and future directions

Radiologists and radiology residents under-relied on the sham-AI assistant, and further investigation is needed to explain this finding and improve human-AI interaction. Nonetheless, trust gained from the pre-drift cases could continue into post-drift cases, highlighting the importance of continuous monitoring for AI drift. Future studies with more readers are needed to confirm these findings, as some results trended in a direction but did not reach statistical significance. In addition, including more readers allows evaluating more factors, such as comparing single-step vs two-step (ours) approaches, reader experience level, and drift magnitude.

## Data Availability

All data produced in the present study are available upon reasonable request to the authors

