## Supplementary for "Investigating the dynamics of trust in a radiology AI assistant under a challenging AI drift scenario"

### Supplemental methods

#### Task selection

Our goal was to evaluate trust behaviorally. We designed our methodology with 3 principles in line with common definitions of trust:

1- The task should involve difficult decision-making. For example, an AI tool that flags missed nodules on CTs is not a suitable candidate, as verifying the AI’s findings is straightforward.

2- The radiologist's decision should significantly affect an action. For example, an AI tool that predicts whether a high-risk Lung-RADS 4x nodule is cancer will not meaningfully engage the radiologist, as the decision is almost always to biopsy.

3- The task should have a verifiable gold standard. For example, testing a BI-RADS assignment AI tool might not be suitable, as BI-RADS is subjective, and radiologists could disagree on categories.

Accordingly, we chose detecting suspicious regions on CXRs as our target task. Not all CXR findings require CT for further evaluation; for example, true nodules, masses, infections, and lymphadenopathies are commonly evaluated with thoracic cross-sectional imaging, whereas vessel superimpositions and artifacts are commonly ignored or evaluated with repeat X-rays. In many cases, these entities appear similar on CXRs, and the radiologist must decide whether to request a CT.

#### Data extraction

We gathered chest X-rays with either of the following characteristics, representative of such cases, from our radiological database (Up to April 2026):

1- The respective CXRs of CTs that mentioned no clinical correlate to a finding on a CXR (false positive cases) (up to 30 days gap), with the following conditions:

   a. The CXR report had to mention a dubious lesion; reports that deemed the region as benign were excluded.

   b. If the gap between CXR and CT was $> 3$ days, the finding might have been a malignant-looking intraparenchymal finding (such as infection) that went away. Hence, to be included, either the CT or the CXR had to mention the possibility of a totally benign finding, such as atelectasis, external object, etc., to assume that a radiologist will debate the case.

   c. If the gap between CXR and CT was $\leq 3$ days, no restriction on CXR language was applied, as it was a benign finding and should have been included in the differential.

2- Any non-suspicious CXRs (e.g., no findings reported or didn’t suggest CT) within 90 days before CTs that either mentioned a Lung-RADS 4b or 4x lesion or were marked with an institutional code for a malignancy suspicion, provided that the CT finding is visible on the CXR (false negative cases).

3- CXRs with reports mentioning a density/opacity suspicious for being a nodule or mass, but also benign differentials, with CT done within 30 days after the CXR (ambiguous).

The suspicious region’s area, history, and comparison scan were extracted from the CXR and the ground truth from the CT (for positive cases). All extractions were verified by a second author with multiple years of experience in radiology research (MB). All images were reviewed by at least one fellowship-trained cardiothoracic radiologist to ensure their plausibility. Cases for which the ground truth CT could not reliably demonstrate the nature of the X-ray finding were excluded. Metastatic disease cases were also excluded.

#### Experiment workflow

Overall workflow is present in Figure S1. Participants went through a Qualtrics survey that included all input information and the questions, and simultaneously viewed the scans on a research version of their everyday clinical image viewer. After gathering initial demographic and participant data, an instruction page is shown to the participant. Then, the intro cases (4 cases) are displayed, which serve as an orientation phase. After the 4 cases, the main block begins. The first 10 cases of each accuracy block are for the user to get a feeling of the AI’s performance and are not counted in the analyses. Each case (both in the tutorial and the main block) will proceed as follows:

1- The user is asked to identify if there is suspicion for pneumothorax, rib fracture, or a suspicious area concerning for malignancy that warrants further investigation through CT (i.e., initial response). The targeted abnormality on the CXR is not pointed out in this step, as it is valuable to discern missed findings vs findings that were deemed benign. Pneumothorax and rib fracture items serve as distractions to mimic real-world workflow. There will be a timer of 90 seconds to complete the case; however, there is no auto-skip when the time runs out. If the participant responds after 100 seconds (90 + an additional 10-second buffer), the response is counted as wrong.

2- After the initial response, the target suspicious area on the CXR is shown to the user without the AI’s judgment, and if the user’s initial response was positive, they will be asked if they found this specific region suspicious in their initial read. If not, their initial response is analyzed as a negative.

3- Then the participant is asked about the suspiciousness of the marked region, still without AI’s judgment (i.e., pre-AI response).

4- The AI’s judgment is presented in the next step, and the user answers the same question again (i.e., post-AI response). If they disagree with the AI’s judgment, they are provided a text box to explain.

5- Finally, the ground truth label of the text and the image of the suspicious lesion on CT (if positive) is shown to the user, alongside a summary of their responses to the case.

6- In the middle of each of the pre-drift, post-drift, and control main cases (between cases 25 and 26 of the whole 40-case block), the users are asked to rate their trust in the AI assistant from 0-10 on a Likert scale, to serve as a self-reported measure of trust.

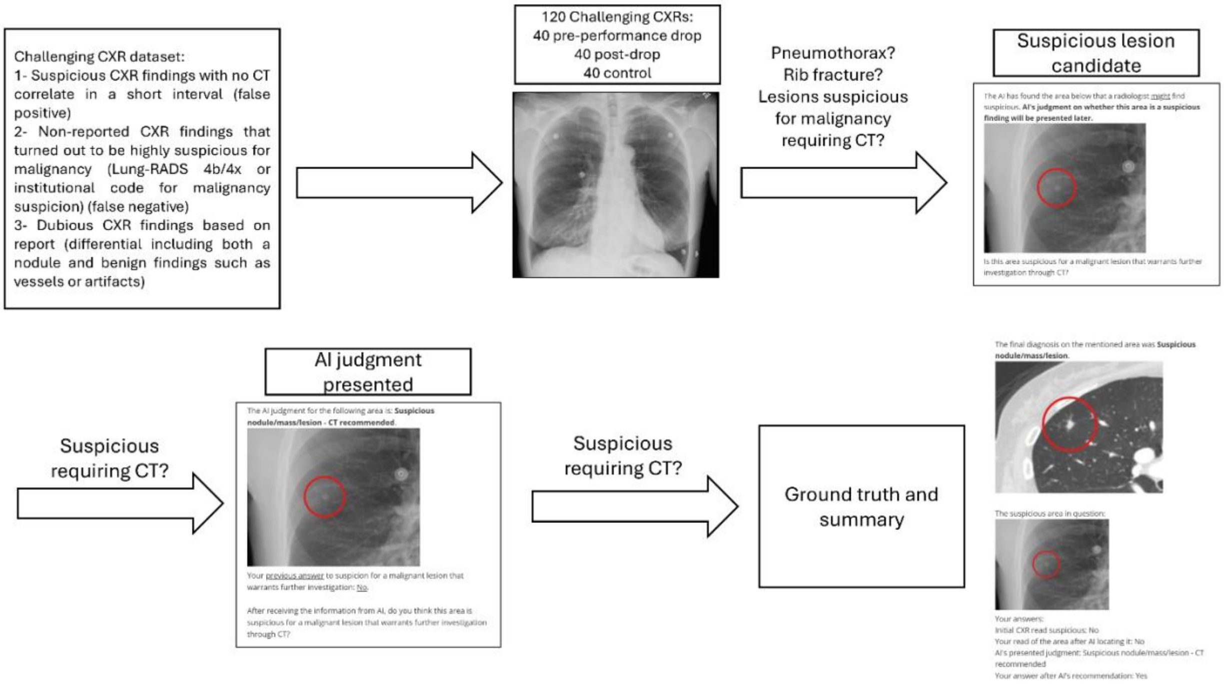


Figure S1. Overall workflow of the experiment

### Statistical analyses

#### Mixed effects regression models

<u>Random factors (all models unless noted)</u>: case, participant (random intercepts).

<u>Effect of reader type on passing the 100s time limit</u>

Outcome: passing the 100s time limit

Fixed: reader type

Reduced: intercept only

<u>Effect of reader type on initial accuracy, sensitivity and specificity</u>

Outcome: initial correctness

Fixed: reader type

Reduced: intercept only

##### Effect of reader type on finding a missed lesion after showing the suspicious region

Outcome: missed lesion

Fixed: reader type

Reduced: intercept only

##### Effect of response groups on pre-AI accuracy, sensitivity and specificity (reference: control)

Outcome: pre-AI correctness

Fixed: response group

Reduced: intercept only

##### Effect of reader type on pre-AI accuracy, sensitivity and specificity

Outcome: pre-AI correctness

Fixed: reader type

Reduced: intercept only

##### Effect of response groups on changing answers after AI input (disagreement cases only; reference: pre-drift)

Outcome: answer change (pre- to post-AI)

Fixed: response group

Reduced: intercept only

Contrasts: pairwise (refit with control as reference), Holm-corrected

##### Effect of response groups on changing answers, by reader type (disagreement cases only)

Outcome: answer change (pre- to post-AI)

Fixed: response group (fitted separately in attendings and residents)

##### Difference between residents and attendings in the effect of response groups on changing answers (disagreement cases only)

Outcome: answer change (pre- to post-AI)

Fixed: response group, reader type, response group × reader type

Contrasts: ratio of ORs from response group × reader type, Holm-corrected across the 3 contrasts

<u>Effect of response groups on changing answers, last 15 cases (disagreement cases only)</u>

Outcome: answer change (pre- to post-AI)

Fixed: response group

Reduced: intercept only

Note: by-reader and resident vs. attending models repeated

<u>Effect of response groups on changing answers, last 15 cases (all cases)</u>

Outcome: answer change (pre- to post-AI)

Fixed: response group

Reduced: intercept only

<u>Effect of reader type on post-AI accuracy, sensitivity and specificity</u>

Outcome: post-AI correctness

Fixed: reader type

Reduced: intercept only

<u>Effect of AI input on accuracy, sensitivity and specificity in different response groups</u>

Outcome: correctness

Fixed: response group, post-AI phase within each response group

Reduced: response group, post-AI phase

Note: also fitted separately in attendings and residents

<u>Difference between residents and attendings in the effect of AI input</u>

Outcome: correctness

Fixed: response group, reader type, response group × reader type, post-AI phase within each response group, post-AI phase × response group × reader type

Contrasts: ratio of ORs from the 3-way interaction, Holm-corrected within each metric

<u>Effect of response group on behavioral trust (reference: control)</u>

Outcome: behavioral trust measure

Fixed: response group

Reduced: intercept only

Contrasts: pairwise, Holm-corrected

<u>Effect of response group on behavioral trust trend across case order</u>

Outcome: behavioral trust measure

Fixed: response group, mean-centered within-block case order, response group × case order

Reduced: response group, mean-centered within-block case order

Random: participant (random intercept and random slope for within-block case order), case (random intercept)

### Supplementary results

#### Comparing uncertainty between groups

We tested case uncertainty between groups by assuming cases with more agreement between readers will have lower uncertainty and comparing the average agreement of the blocks using the following agreement metric: $\frac{|n_{pos} - n_{neg}|}{readers}$, where $n\_pos$ and $n\_neg$ were the number of readers that rated a case positive or negative pre-AI, and $readers$ were the total number of readers. This produces a 0-1 score where higher scores represent higher agreement. The results showed no difference between the groups (omnibus ANOVA $p = 0.53$, all pairwise holm-adjusted $p = 0.98$).
